# Role of the Interventricular Septum in the Abnormal Right Heart Hemodynamic Response to Exercise in Heart Failure: A 3D Echo and Gas Exchange Analysis Study

**DOI:** 10.64898/2026.12.01.26369452

**Authors:** Giulia Crisci, Violetta Serrantoni, Maurizio Losito, Filippo Nebiacolombo, Gabriele Federico, Jan Verweft, Guido Claessen, Antonio Cittadini, Eduardo Bossone, Marco Guazzi

## Abstract

**Background:** In heart failure (HF), abnormal ventricular interdependence is a key to an impaired cardiac dynamics and symptoms. We focused on interventricular septum (IVS) morphology as a contributor to exercise impairment focusing on right ventricular (RV) to pulmonary circulation (Pc) uncoupling, gas exchange impairment, and clinical outcomes.

**Methods and Results:** 52 HF patients (31 HFpEF and 21 HFrEF) and 19 controls underwent a CPET imaging. IVS geometry was obtained by a 3D mesh echo reconstruction algorithm at end-diastole (ED) and end-systole (ES).

An abnormal IVS curvature was observed in both HF with HFrEF, exhibiting a more pronounced leftward configuration at rest and during exercise (rest= −0.012±0.005 at ED and −0.014±0.005 at ES; peak= −0.012±0.003 at ED, −0.012±0.006 at ES). HFpEF exhibited a leftward septum shift only at peak exercise (rest=−0.017±0.003 at ED, =−0.019±0.008 at ES; peak= −0.013±0.006 at ED, −0.014 [−0.016; - 0.005] at ES) compared to controls (rest=-0.016 [−0.019; −0.012] at ED and −0.018 [−0.021; - 0.011] at ES; peak= −0.016±0.006 at ED, −0.018±0.009 at ES). The IVS curvature correlated with peak VO_2_ in HFrEF (r=-0.67, p<0.05), while in HFpEF with PASP (r=0.65 and 0.69, p<0.05; ED and ES, respectively) and E/e’ (r=0.53, p<0.05; ED). A progressive alteration in IVS curvature paralleled a TAPSE/PASP decrease. The exercise IVS was associated with cardiovascular mortality and hospitalization (χ² (1, n=52) = 10.36, p = 0.001).

**Conclusion:** In HF, IVS positioning yields to an altered cardiac reserve, RV to Pc uncoupling, impaired peak VO_2_ and unfavorable outcomes. Findings prospect a role for impacting on IVS altered geometry.

---

In physiological conditions, the interventricular septum (IVS) position is medial and plays a basic role in left and right cardiac dynamics, mediating contractility, relaxation, and electrical conduction propagation^1,2^. These activities participate in the complex process of ventricular interdependence, making the cardiac chambers a single functional unit^3,4^.

The IVS contraction contributes to approximately 60% of right ventricular (RV) contraction^5^, and even fine changes in the morphology may impair the overall cardiac reserve.

Although the changes in RV shape and the IVS dynamic have been widely explored in the advanced pulmonary arterial hypertension (PAH) setting^4,6,7^, the effects of the IVS flattening disposition and the different degrees of IVS curvature still represent a challenging area of investigation in heart failure (HF) of different left ventricular ejection fractions^1^. The 4D echo reconstruction of the right heart morphology at rest and during exercise precisely defines its volumetric and functional changes during exercise. The post-processing elaboration of 4D images may then offer a unique opportunity to study the interventricular septum morphology and position, yielding a higher potential to understand the role *of biventricular interaction*^1,3^.

It is well established that impaired exercise performance is linked to the altered ventricular interdependence^8–10^, but it remains undefined how the IV septum may mediate cardiac cycle derangement and how the abnormal RV septal configuration may affect RV to Pc uncoupling as a further step in the maladaptive mechanical and functional response to exercise. Quantification of exercise intolerance by gas exchange with cardiopulmonary exercise testing^7^ combined with stress echocardiography (i.e., CPET imaging) allows for a comprehensive evaluation of these aspects.

Aims of the present study were to define: 1) the extent of IVS changes between rest and peak exercise evaluation in HF of different LVEF; 2) the association between the exercise-induced IVS displacement and cardiac determinants during exercise; 3) the role of dynamic IVS configuration abnormalities in RV to Pc uncoupling; 4) the association between IVS displacement and clinical outcomes.

## METHODS

### Study population

150 consecutive HF patients were prospectively screened at the echocardiography laboratory at the HF unit of the San Paolo Hospital, University of Milan, Italy, from January 2024 to April 2025. Inclusion criteria were diagnosed HF with preserved or reduced EF in stable conditions in the last three months, and optimized therapy. Exclusion criteria were left bundle branch block, congenital cardiomyopathy, cardiac surgery, active cancer, moderate or severe valvular disease, severe kidney disease, pulmonary hypertension, severe respiratory disease, anemia, and inadequate acoustic windows.

19 healthy subjects were included as the control population, age-, sex-, and BMI-matched. All subjects underwent a maximal combined echocardiography stress and cardiopulmonary test (CPET imaging). All participating patients gave written informed consent.

### Study Protocol

All examinations were preceded by a functional pulmonary evaluation by spirometry test to identify lung abnormalities among exercise intolerance determinants.

### CPET Imaging Protocol

All patients underwent a comprehensive transthoracic echocardiography examination at rest (Philips, iE33 Amsterdam) according to international Guidelines^11^.

Standard 12-lead electrocardiography (ECG), heart rate (HR), and blood pressure (BP) were monitored continuously and recorded at rest, at the end of each stage, and during the recovery period. A complete standard M-mode, 2D, Doppler, doppler TDI, and 3D examination was performed. Left ventricle (LV) volumes and EF were calculated using the biplane disc summation method. Stroke volume (SV) was obtained by the left ventricle outflow tract (LVOT) and LVOT velocity time integral (VTI). The LVOT diameter was measured in the parasternal long-axis view in mid-systole, and LVOT-VTI uses pulsed wave Doppler in either the apical long-axis or 5-chamber view. Delta SV was calculated as the difference between the SV peak and the SV rest. Cardiac output (CO) was calculated as the product of heart rate (HR) and SV.

RV size was assessed by measuring end-diastolic and end-systolic RV areas, and RV systolic function was assessed by fractional area change, M-mode-derived tricuspid annular plane systolic excursion (TAPSE), and S’ TDI.

Pulmonary artery systolic pressure (PASP) was calculated from the peak tricuspid regurgitation velocity by continuous wave Doppler as PASP = 4 × (peak velocityTR^2^) + 5. We calculate the TAPSE/PASP ratio as a simple echo-surrogate of right ventricle to pulmonary circulation coupling. Mean pulmonary artery pressure (mPAP) was calculated based on Chemla’s formula^12^.

The CPET module allows breath-by-breath gas exchange measurements to analyze the ventilatory efficiency by measuring exercise-induced changes in the dead space volume to tidal volume ratio (VD/VT) and breathing reserve, evidence of ventilation/perfusion mismatch by measuring the slope of VE to carbon dioxide production (VE/VCO_2_ slope), to find the presence of exercise oscillatory ventilation (EOV). Furthermore, CPET-derived parameters investigated were the VO2/work ratio and oxygen pulse (VO_2_/HR). During exercise VO_2_/work trajectory plots the relationship between VO_2_ and increased workload. Patients pedaled against an increasing workload at a constant cadence (usually 60 rpm). The workload escalates gradually while imaging is performed by stress echocardiography. <u>RV shape quantification and IVS curvature:</u> 3D-imaging of the RV chamber was acquired from a modified apical 4-chamber view, with image depth and sector were optimized to achieve frame rates >20 Hz and examined off-line using by commercial software (4D RV-function 1.1, Tomtec Imaging Systems, Unterschleissheim, Germany). RV volumes were semiautomatically computed throughout the entire cardiac cycle, from which end-diastolic volume (EDV) and end-systolic volume (ESV) were obtained, and stroke volume (SV), EF, and systolic parameters were calculated. The 3D meshed reconstruction obtained from Tomtec was elaborated with a custom-made algorithm on commercial software (MATLAB version R2024b, Natick, Massachusetts) to calculate the mean curvature of IVS in the body and apical regions. The 3D reconstructions were plotted with a colorimetric curvature map for qualitative evaluation of the change in curvature. *Figure 1*.

**Figure 1.**
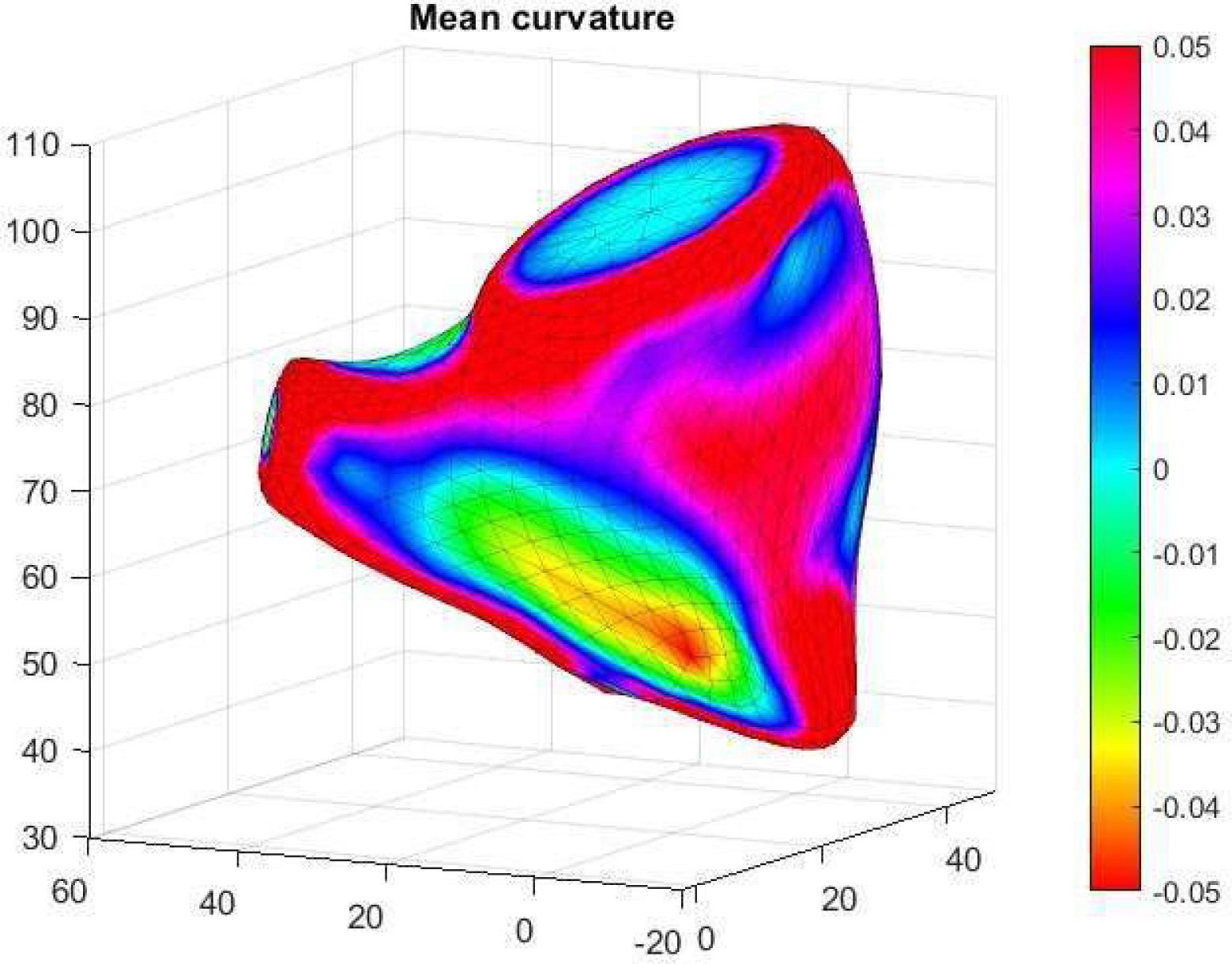
Methodological approach to interventricular septum measurements. Three-dimensional (3D) reconstructions of the right ventricle were plotted with a colorimetric curvature map to enable qualitative evaluation of the curvature grade. This reconstruction was obtained from a 3D acquisition of the right chamber using a modified apical four-chamber view, and was examined ofline using commercial software (4D RV-Function 1.1, Tomtec Imaging Systems, Unterschleissheim, Germany). Volumes were semi-automatically computed throughout the entire cardiac cycle, and the 3D meshed reconstruction obtained from Tomtec was elaborated at two time points: end-diastole and end-systole. A custom-made algorithm was used on commercial software (MATLAB version R2024b, Natick, Massachusetts) to calculate the mean curvature of the interventricular septum (IVS) and to obtain the 3D meshed reconstruction with colours.

We acquired measurements of curvature during end-diastole (ED), identified as the frame before tricuspid valve closure and at end-systole (ES) phases, when RV is respectively the largest and smallest parametric curvature map. All measurements were indexed for 3D volume in ED and ES. According to septum convexity, a rightward (physiologic) curvature was denoted as a negative value, and a leftward curvature as a positive value. We considered the mean curvature calculated by ED and ES curvature at rest and at peak in each group.

In 20 randomly selected patients, IVS curvature was re-measured by the same observer (intra-observer) and by a second blinded observer (inter-observer). Variability was calculated as the absolute difference between paired measurements, expressed as a percentage of their mean, and averaged across patients.

### Statistical analysis

Data were analyzed using SPSS version 25.0 (SPSS Inc, Chicago, Illinois, USA). A value of p<0.05 was considered statistically significant. The distribution of variables was assessed using the Shapiro-Wilk test. Parametric data are presented as mean ± standard deviation (SD), and non-parametric data are reported as median [interquartile range (IR 25-75)]. ANOVA test was applied for intergroup comparisons for parametric data, while non-parametric data comparisons were analyzed through the Kruskal–Wallis. Pearson correlation coefficients were calculated for parametric data, and Spearman correlation for non-parametric data, were determined to assess the relationships between septum curvature, peak VO_2_, TAPSE/PASP, and CO at rest and peak exercise, and CPET parameters. A multivariable linear regression was performed to assess the association between clinical predictors and end-diastolic septal curvature at peak exercise in the HFrEF, HFpEF, and control group. Established exercise hemodynamic predictors of heart failure were employed as variables (i.e. VO_2_ peak, HR peak, CO peak, PASP peak). A model was applied for ED peak curvature.

To assess whether differences in IVS were independent of potential confounders, a multinomial logistic regression analysis was performed including age, sex, BMI, arterial hypertension, diabetes mellitus, dyslipidemia, and atrial fibrillation as covariates.

The composite endpoint was defined as cardiovascular mortality and cardiovascular hospitalization. The chi-square test and Fisher’s exact test, as appropriate, were used to assess associations between septal curvature worsening and the composite endpoint.

## RESULTS

As reported in the flow chart (*Figure 2*), 250 subjects underwent CPET imaging during the study period; 150 were screened for enrollment. 79 were excluded based on entry criteria, and 52 patients (21 HFrEF and 31 HFpEF), along with 19 controls, were enrolled. Population baseline characteristics are reported in *Table 1.* 19 healthy subjects served as controls. The HFpEF population was significantly older than HFrEF. The female sex was more represented in the HFpEF vs HFrEF (71,4% vs 24% in the HFrEF). Both HF populations and controls exhibited hemoglobin levels within normal range (12.86 ± 1.17 gr/dl in HFpEF, 13.99 ± 1.80 gr/dl in HFrEF, 13.79 ± 1.15 g/dL in controls). Body mass index (BMI) was higher in both HF groups vs controls. HF populations presented a similar distribution of comorbidities as type 2 diabetes, systemic arterial hypertension, dyslipidemia, chronic kidney disease (CKD), and chronic obstructive pulmonary disease (COPD). Statistically significant differences were observed between the two HF phenotypes in atrial fibrillation, calcium channel blockers, sacubitril/valsartan, oral anticoagulants, and gliflozins use.

**Figure 2.**
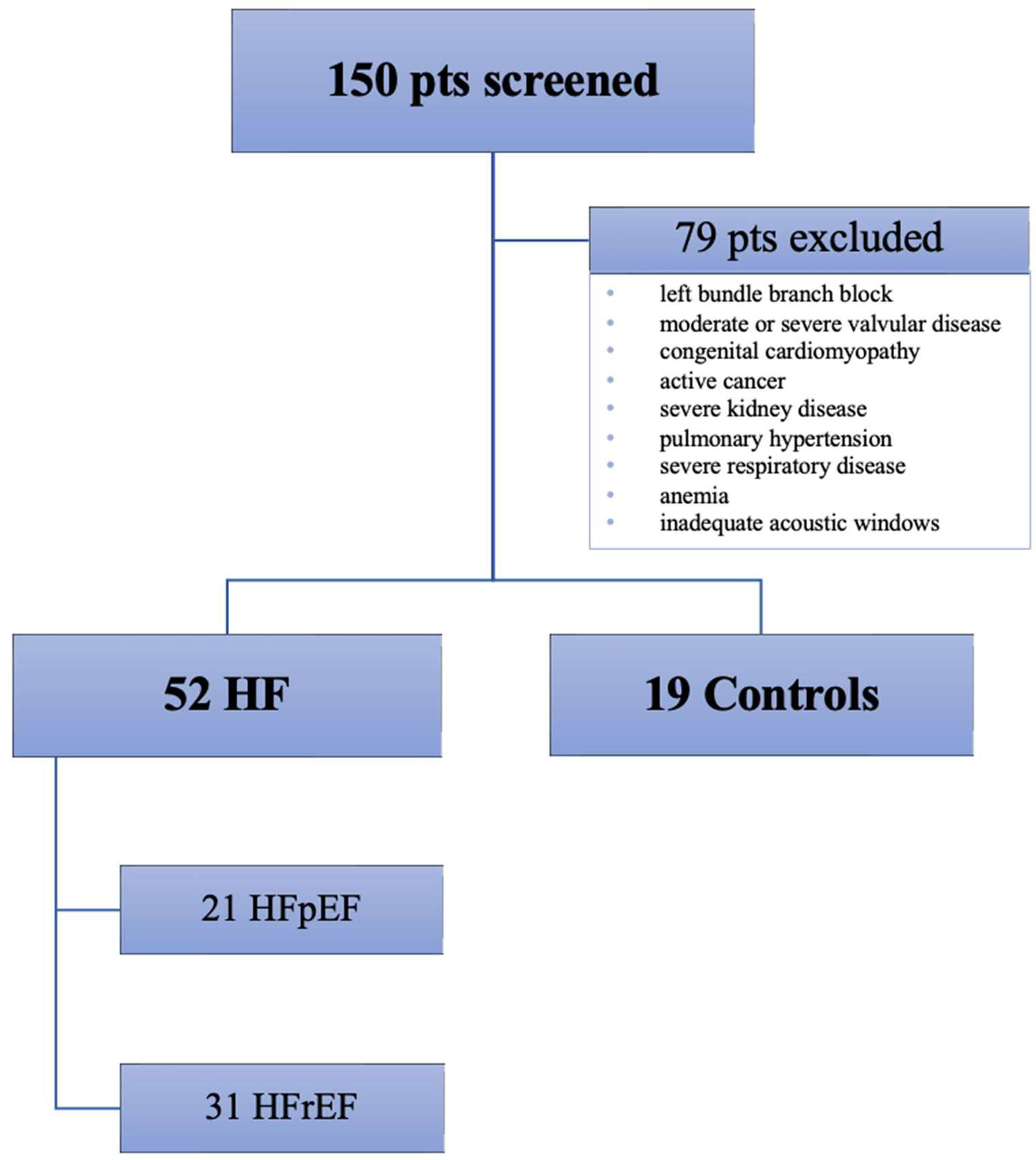
Flow-chart of the study.

**Table 1.**
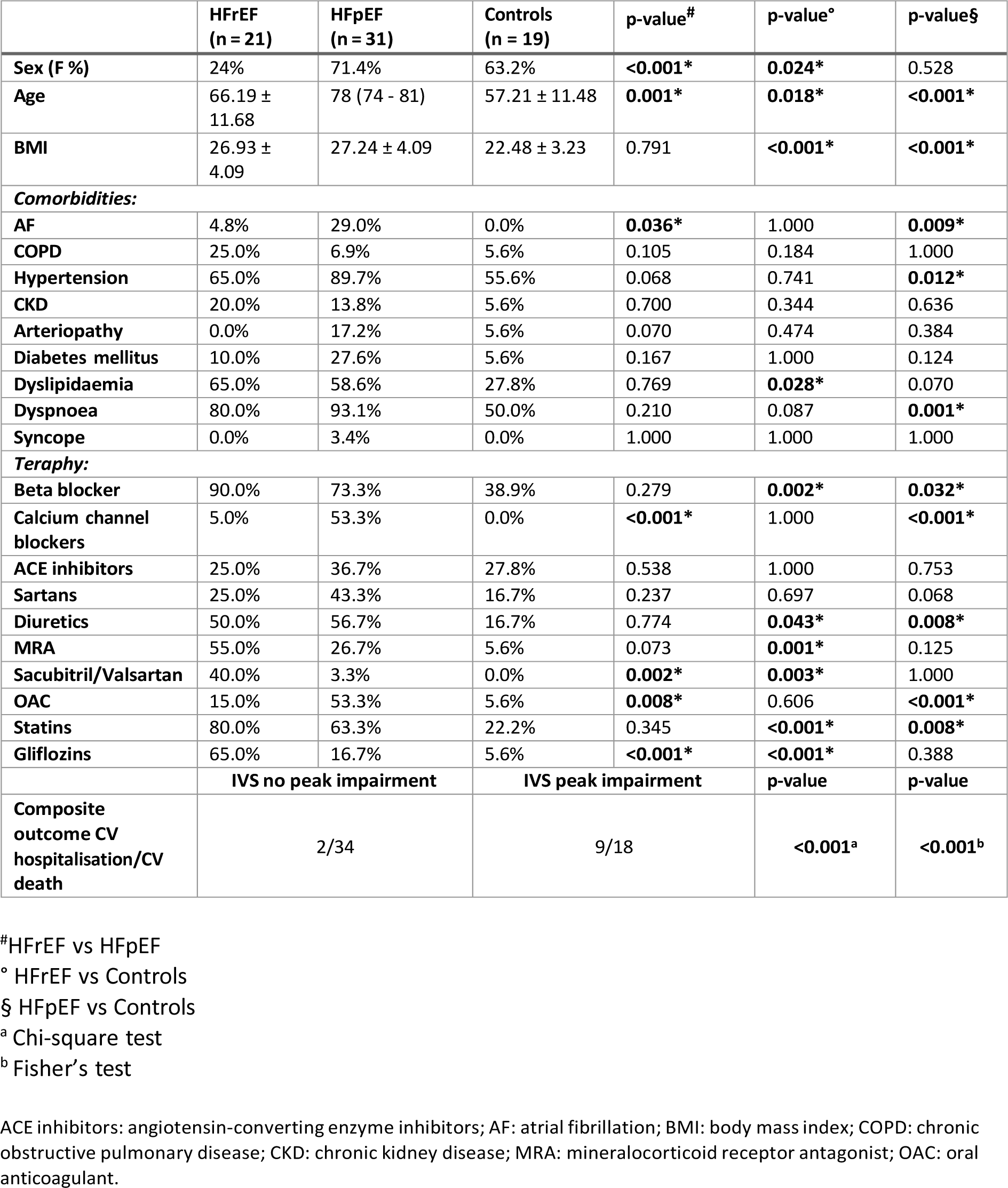
Demographics, Comorbidities and Therapy Data.

|  | **HFrEF<br>(n = 21)** | **HFpEF<br>(n = 31)** | **Controls<br>(n = 19)** | **p-value<sup>#</sup>** | **p-value°** | **p-value§** |
|---|---|---|---|---|---|---|
| **Sex (F %)** | 24% | 71.4% | 63.2% | **<0.001\*** | **0.024\*** | 0.528 |
| **Age** | 66.19 ± 11.68 | 78 (74 - 81) | 57.21 ± 11.48 | **0.001\*** | **0.018\*** | **<0.001\*** |
| **BMI** | 26.93 ± 4.09 | 27.24 ± 4.09 | 22.48 ± 3.23 | 0.791 | **<0.001\*** | **<0.001\*** |
| ***Comorbidities:*** |  |  |  |  |  |  |
| **AF** | 4.8% | 29.0% | 0.0% | **0.036\*** | 1.000 | **0.009\*** |
| **COPD** | 25.0% | 6.9% | 5.6% | 0.105 | 0.184 | 1.000 |
| **Hypertension** | 65.0% | 89.7% | 55.6% | 0.068 | 0.741 | **0.012\*** |
| **CKD** | 20.0% | 13.8% | 5.6% | 0.700 | 0.344 | 0.636 |
| **Arteriopathy** | 0.0% | 17.2% | 5.6% | 0.070 | 0.474 | 0.384 |
| **Diabetes mellitus** | 10.0% | 27.6% | 5.6% | 0.167 | 1.000 | 0.124 |
| **Dyslipidaemia** | 65.0% | 58.6% | 27.8% | 0.769 | **0.028\*** | 0.070 |
| **Dyspnoea** | 80.0% | 93.1% | 50.0% | 0.210 | 0.087 | **0.001\*** |
| **Syncope** | 0.0% | 3.4% | 0.0% | 1.000 | 1.000 | 1.000 |
| ***Teraphy:*** |  |  |  |  |  |  |
| **Beta blocker** | 90.0% | 73.3% | 38.9% | 0.279 | **0.002\*** | **0.032\*** |
| **Calcium channel blockers** | 5.0% | 53.3% | 0.0% | **<0.001\*** | 1.000 | **<0.001\*** |
| **ACE inhibitors** | 25.0% | 36.7% | 27.8% | 0.538 | 1.000 | 0.753 |
| **Sartans** | 25.0% | 43.3% | 16.7% | 0.237 | 0.697 | 0.068 |
| **Diuretics** | 50.0% | 56.7% | 16.7% | 0.774 | **0.043\*** | **0.008\*** |
| **MRA** | 55.0% | 26.7% | 5.6% | 0.073 | **0.001\*** | 0.125 |
| **Sacubitril/Valsartan** | 40.0% | 3.3% | 0.0% | **0.002\*** | **0.003\*** | 1.000 |
| **OAC** | 15.0% | 53.3% | 5.6% | **0.008\*** | 0.606 | **<0.001\*** |
| **Statins** | 80.0% | 63.3% | 22.2% | 0.345 | **<0.001\*** | **0.008\*** |
| **Gliflozins** | 65.0% | 16.7% | 5.6% | **<0.001\*** | **<0.001\*** | 0.388 |
|  | **IVS no peak impairment** |  | **IVS peak impairment** |  | **p-value** | **p-value** |
| **Composite outcome CV hospitalisation/CV death** | 2/34 |  | 9/18 |  | **<0.001**<sup>a</sup> | **<0.001**<sup>b</sup> |

<sup>#</sup>HFrEF vs HFpEF
° HFrEF vs Controls
§ HFpEF vs Controls
<sup>a</sup> Chi-square test
<sup>b</sup> Fisher’s test
ACE inhibitors: angiotensin-converting enzyme inhibitors; AF: atrial fibrillation; BMI: body mass index; COPD: chronic obstructive pulmonary disease; CKD: chronic kidney disease; MRA: mineralocorticoid receptor antagonist; OAC: oral anticoagulant.

### Hemodynamic and Exercise Gas-Exchange Analysis (*Table 2*)

Compared to controls, both HF groups exhibited a lower peak VO_2_ and a higher VE/VCO_2_ slope. HFrEF exhibited higher LV volumes than controls and HFpEF; left atrial volume was significantly higher in HF patients. PASP was higher in HFpEF vs HFrEF patients at rest, whereas it increased similarly at peak exercise (*Figure 3-4*).

**Figure 3.**
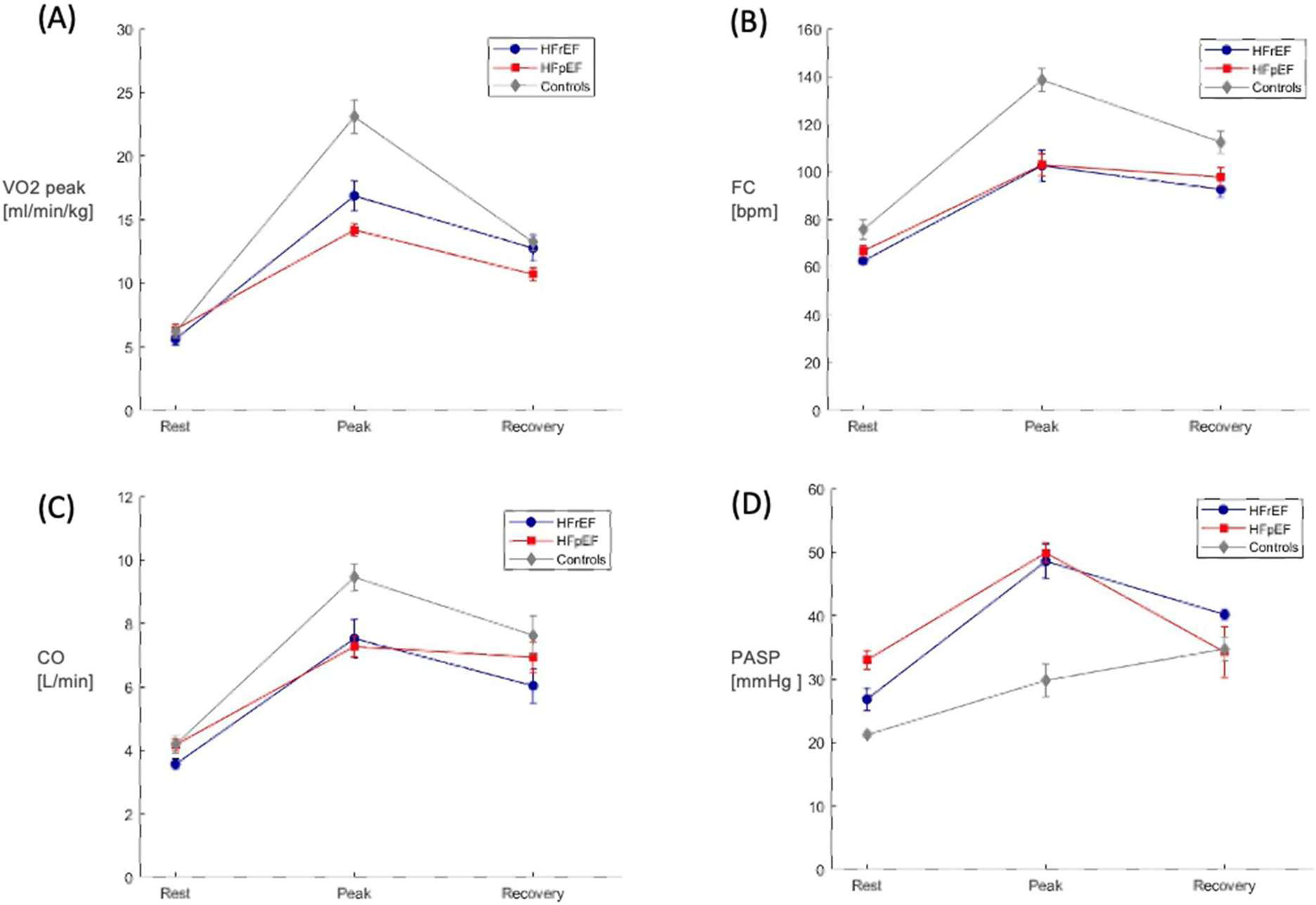
Normalized end-diastolic and end-systolic curvature at rest, during exercise and recovery in the 3 groups. Error bars indicate the standard error of the mean.

**Figure 4.**
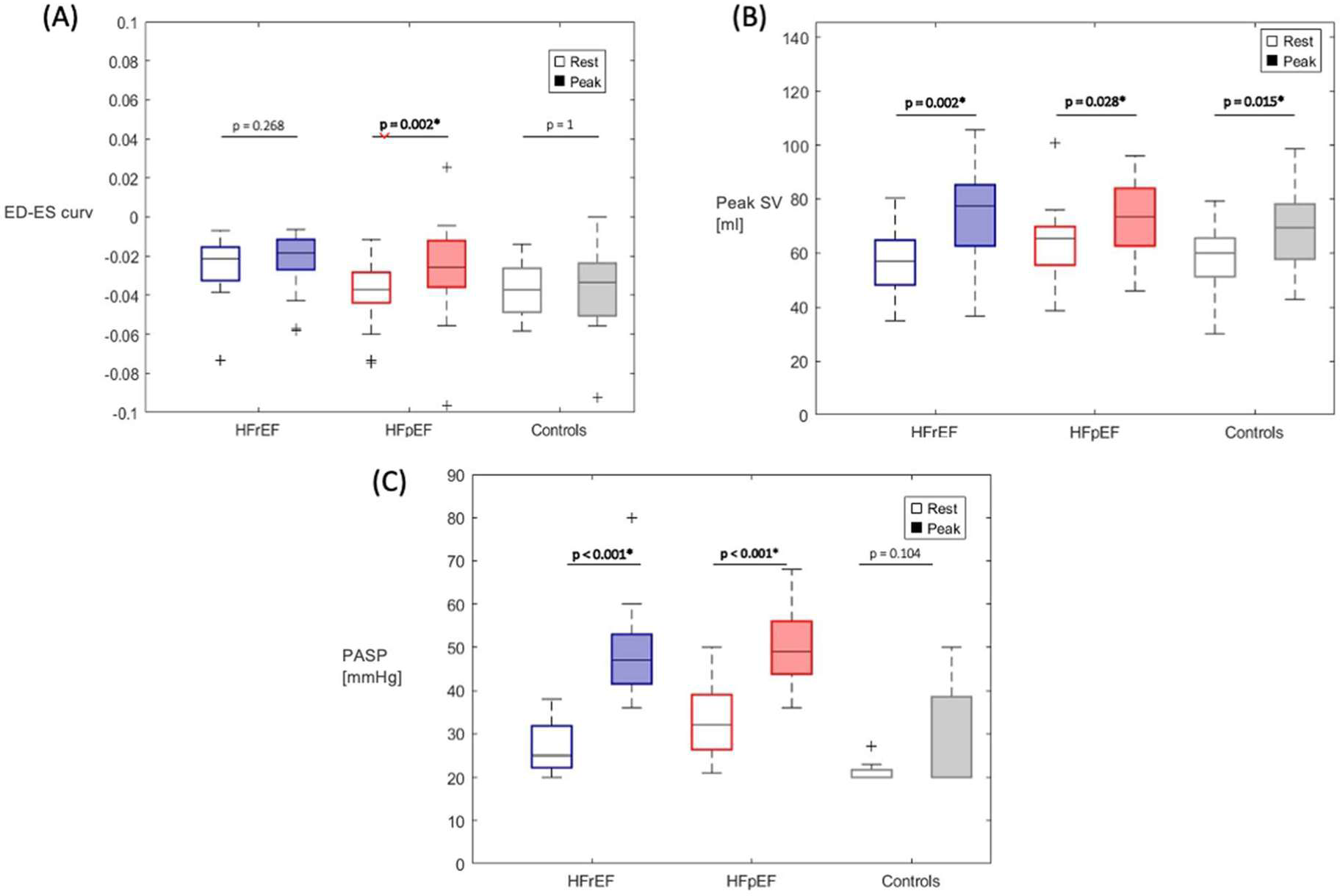
Boxplot of rest and peak ED-ES curvature (A), rest and peak SV (B), rest and peak PASP (C) in the 3 groups.

**Table 2.**
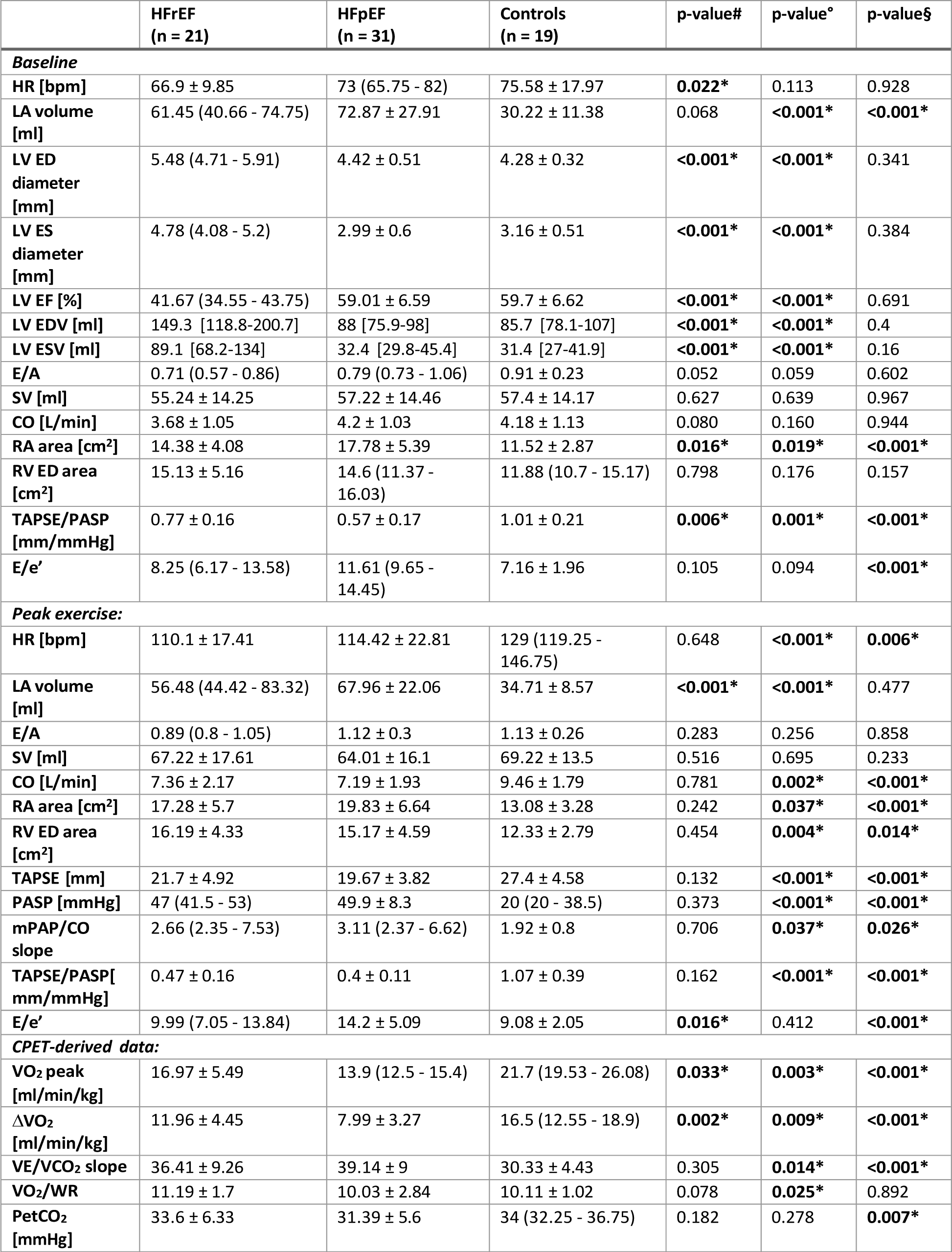
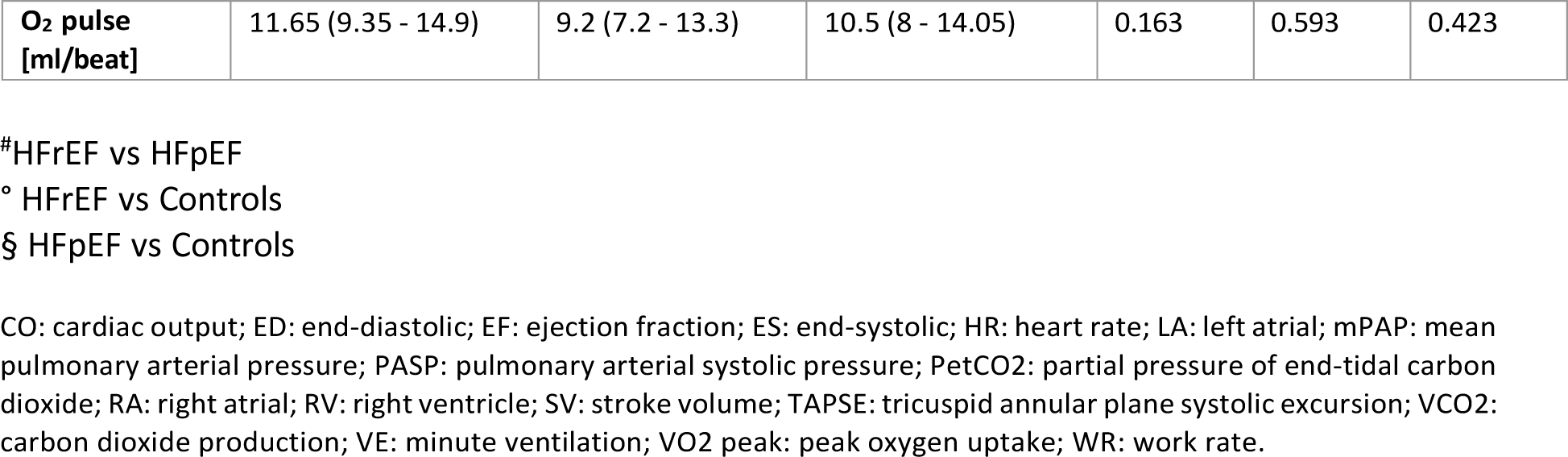
Hemodynamic and Gas Exchange Baseline and Peak exercise Parameters.

|  | **HFrEF<br>(n = 21)** | **HFpEF<br>(n = 31)** | **Controls<br>(n = 19)** | **p-value#** | **p-value°** | **p-value§** |
|---|---|---|---|---|---|---|
| ***Baseline*** |  |  |  |  |  |  |
| **HR [bpm]** | 66.9 ± 9.85 | 73 (65.75 - 82) | 75.58 ± 17.97 | **0.022\*** | 0.113 | 0.928 |
| **LA volume [ml]** | 61.45 (40.66 - 74.75) | 72.87 ± 27.91 | 30.22 ± 11.38 | 0.068 | **<0.001\*** | **<0.001\*** |
| **LV ED diameter [mm]** | 5.48 (4.71 - 5.91) | 4.42 ± 0.51 | 4.28 ± 0.32 | **<0.001\*** | **<0.001\*** | 0.341 |
| **LV ES diameter [mm]** | 4.78 (4.08 - 5.2) | 2.99 ± 0.6 | 3.16 ± 0.51 | **<0.001\*** | **<0.001\*** | 0.384 |
| **LV EF [%]** | 41.67 (34.55 - 43.75) | 59.01 ± 6.59 | 59.7 ± 6.62 | **<0.001\*** | **<0.001\*** | 0.691 |
| **LV EDV [ml]** | 149.3 [118.8-200.7] | 88 [75.9-98] | 85.7 [78.1-107] | **<0.001\*** | **<0.001\*** | 0.4 |
| **LV ESV [ml]** | 89.1 [68.2-134] | 32.4 [29.8-45.4] | 31.4 [27-41.9] | **<0.001\*** | **<0.001\*** | 0.16 |
| **E/A** | 0.71 (0.57 - 0.86) | 0.79 (0.73 - 1.06) | 0.91 ± 0.23 | 0.052 | 0.059 | 0.602 |
| **SV [ml]** | 55.24 ± 14.25 | 57.22 ± 14.46 | 57.4 ± 14.17 | 0.627 | 0.639 | 0.967 |
| **CO [L/min]** | 3.68 ± 1.05 | 4.2 ± 1.03 | 4.18 ± 1.13 | 0.080 | 0.160 | 0.944 |
| **RA area [cm<sup>2</sup>]** | 14.38 ± 4.08 | 17.78 ± 5.39 | 11.52 ± 2.87 | **0.016\*** | **0.019\*** | **<0.001\*** |
| **RV ED area [cm<sup>2</sup>]** | 15.13 ± 5.16 | 14.6 (11.37 - 16.03) | 11.88 (10.7 - 15.17) | 0.798 | 0.176 | 0.157 |
| **TAPSE/PASP [mm/mmHg]** | 0.77 ± 0.16 | 0.57 ± 0.17 | 1.01 ± 0.21 | **0.006\*** | **0.001\*** | **<0.001\*** |
| **E/e’** | 8.25 (6.17 - 13.58) | 11.61 (9.65 - 14.45) | 7.16 ± 1.96 | 0.105 | 0.094 | **<0.001\*** |
| ***Peak exercise:*** |  |  |  |  |  |  |
| **HR [bpm]** | 110.1 ± 17.41 | 114.42 ± 22.81 | 129 (119.25 - 146.75) | 0.648 | **<0.001\*** | **0.006\*** |
| **LA volume [ml]** | 56.48 (44.42 - 83.32) | 67.96 ± 22.06 | 34.71 ± 8.57 | **<0.001\*** | **<0.001\*** | 0.477 |
| **E/A** | 0.89 (0.8 - 1.05) | 1.12 ± 0.3 | 1.13 ± 0.26 | 0.283 | 0.256 | 0.858 |
| **SV [ml]** | 67.22 ± 17.61 | 64.01 ± 16.1 | 69.22 ± 13.5 | 0.516 | 0.695 | 0.233 |
| **CO [L/min]** | 7.36 ± 2.17 | 7.19 ± 1.93 | 9.46 ± 1.79 | 0.781 | **0.002\*** | **<0.001\*** |
| **RA area [cm<sup>2</sup>]** | 17.28 ± 5.7 | 19.83 ± 6.64 | 13.08 ± 3.28 | 0.242 | **0.037\*** | **<0.001\*** |
| **RV ED area [cm<sup>2</sup>]** | 16.19 ± 4.33 | 15.17 ± 4.59 | 12.33 ± 2.79 | 0.454 | **0.004\*** | **0.014\*** |
| **TAPSE [mm]** | 21.7 ± 4.92 | 19.67 ± 3.82 | 27.4 ± 4.58 | 0.132 | **<0.001\*** | **<0.001\*** |
| **PASP [mmHg]** | 47 (41.5 - 53) | 49.9 ± 8.3 | 20 (20 - 38.5) | 0.373 | **<0.001\*** | **<0.001\*** |
| **mPAP/CO slope** | 2.66 (2.35 - 7.53) | 3.11 (2.37 - 6.62) | 1.92 ± 0.8 | 0.706 | **0.037\*** | **0.026\*** |
| **TAPSE/PASP[mm/mmHg]** | 0.47 ± 0.16 | 0.4 ± 0.11 | 1.07 ± 0.39 | 0.162 | **<0.001\*** | **<0.001\*** |
| **E/e’** | 9.99 (7.05 - 13.84) | 14.2 ± 5.09 | 9.08 ± 2.05 | **0.016\*** | 0.412 | **<0.001\*** |
| ***CPET-derived data:*** |  |  |  |  |  |  |
| **VO<sub>2</sub> peak [ml/min/kg]** | 16.97 ± 5.49 | 13.9 (12.5 - 15.4) | 21.7 (19.53 - 26.08) | **0.033\*** | **0.003\*** | **<0.001\*** |
| **ΔVO<sub>2</sub> [ml/min/kg]** | 11.96 ± 4.45 | 7.99 ± 3.27 | 16.5 (12.55 - 18.9) | **0.002\*** | **0.009\*** | **<0.001\*** |
| **VE/VCO<sub>2</sub> slope** | 36.41 ± 9.26 | 39.14 ± 9 | 30.33 ± 4.43 | 0.305 | **0.014\*** | **<0.001\*** |
| **VO<sub>2</sub>/WR** | 11.19 ± 1.7 | 10.03 ± 2.84 | 10.11 ± 1.02 | 0.078 | **0.025\*** | 0.892 |
| **PetCO<sub>2</sub> [mmHg]** | 33.6 ± 6.33 | 31.39 ± 5.6 | 34 (32.25 - 36.75) | 0.182 | 0.278 | **0.007\*** |
| **O<sub>2</sub> pulse [ml/beat]** | 11.65 (9.35 - 14.9) | 9.2 (7.2 - 13.3) | 10.5 (8 - 14.05) | 0.163 | 0.593 | 0.423 |

<sup>#</sup>HFrEF vs HFpEF
° HFrEF vs Controls
§ HFpEF vs Controls
CO: cardiac output; ED: end-diastolic; EF: ejection fraction; ES: end-systolic; HR: heart rate; LA: left atrial; mPAP: mean pulmonary arterial pressure; PASP: pulmonary arterial systolic pressure; PetCO2: partial pressure of end-tidal carbon dioxide; RA: right atrial; RV: right ventricle; SV: stroke volume; TAPSE: tricuspid annular plane systolic excursion; VCO2: carbon dioxide production; VE: minute ventilation; VO2 peak: peak oxygen uptake; WR: work rate.

A significant difference in CO peak and HR peak was observed between HF of any LVEF and controls (*Figure 4*).

### IVS Configuration and its Relationship to Volumes, Hemodynamics and Functional Capacity (*Table 3* and *Figure 4-5*)

Compared to controls, HF patients typically showed an abnormal and opposite IVS position with a leftward configuration either at rest and peak exercise. Interestingly, HFpEF did not exhibit a statistically significant IVS leftward shift at ED and ES at rest, whereas an abnormal IVS change in configuration occurred at peak exercise.

**Figure 5.**
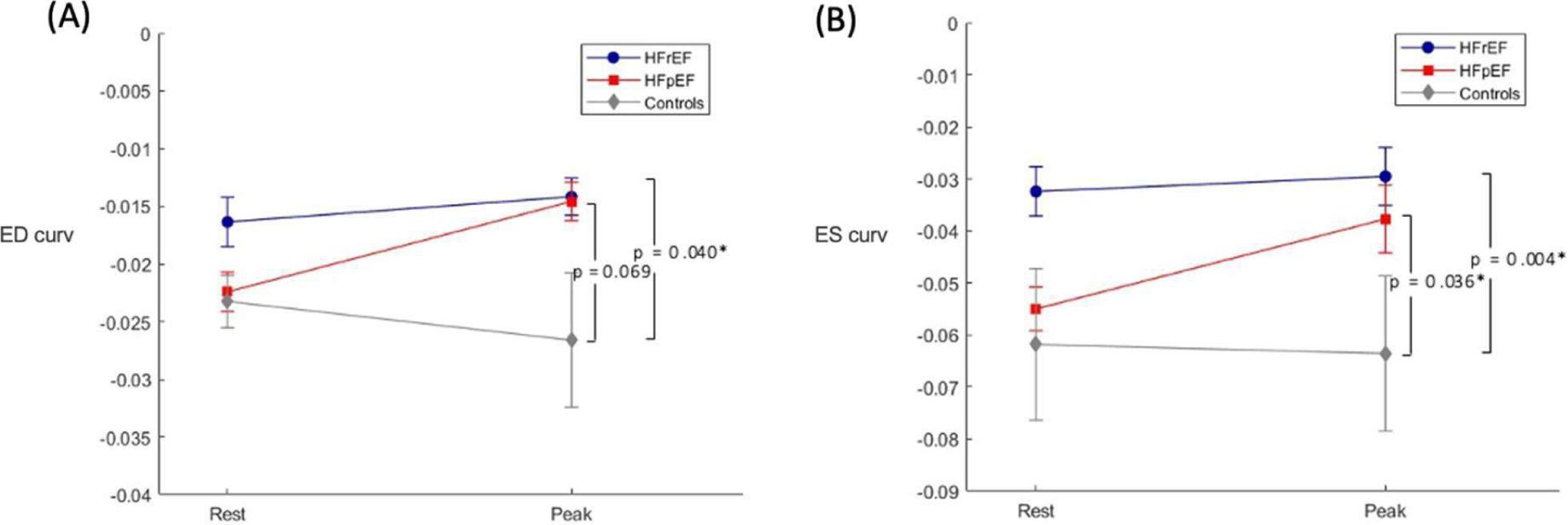
Interventricular septum end-diastolic (A) and end-systolic (B) curvature adaptation at peak of exercise.

**Table 3.** Septal Curvatures and Tomtec Measures at Rest and Peak Exercise.

|  | **HFrEF<br>(n = 21)** | **HFpEF<br>(n = 31)** | **Controls<br>(n = 19)** | **p-value<sup>#</sup>** | **p-value°** | **p-value§** |
|---|---|---|---|---|---|---|
| ***Curvature Rest:*** |  |  |  |  |  |  |
| **Norm ED curvature [1/mm/ml]** | -0.016 ± 0.01 | -0.022 ± 0.009 | -0.023 ± 0.01 | **0.033\*** | **0.034\*** | 0.772 |
| **Norm ES curvature [1/mm/ml]** | -0.026 (-0.038 - -0.019) | -0.053 (-0.06 - -0.044) | -0.041 (-0.072 - -0.033) | **<0.001\*** | **0.009\*** | 0.513 |
| **Norm ED-ES curvature [1/mm/ml]** | -0.021 (-0.032 - -0.015) | -0.037 (-0.044 - -0.028) | -0.037 (-0.049 - -0.026) | **<0.001\*** | **0.006\*** | 0.866 |
| ***Curvature Peak:*** |  |  |  |  |  |  |
| **Norm ED curvature [1/mm/ml]** | -0.012 (-0.022 - -0.008) | -0.01 ± 0.01 | -0.02 (-0.03 - -0.012) | 0.514 | **0.040\*** | 0.069 |
| **Norm ES curvature [1/mm/ml]** | -0.019 (-0.037 - -0.013) | -0.03 (-0.05 - -0.02) | -0.044 (-0.075 - -0.036) | 0.255 | **0.004\*** | **0.036\*** |
| **Norm ED-ES curvature [1/mm/ml]** | -0.018 (-0.027 - -0.011) | -0.026 (-0.036 - -0.012) | -0.033 (-0.05 - -0.024) | 0.296 | **0.007\*** | **0.048\*** |
| ***Tomtec parameters at peak:*** |  |  |  |  |  |  |
| **RVEDV [ml]** | 105.81 (75.67 - 122.71) | 71.49 (59.73 - 91.83) | 73.17 ± 20.43 | **0.013\*** | **0.004\*** | 0.764 |
| **RVEDVi [ml/m<sup>2</sup>]** | 49.65 (43.07 - 67.38) | 41.49 (37.94 - 50.33) | 43.46 ± 11.76 | **0.046\*** | 0.058 | 0.984 |
| **RVESV [ml]** | 51.23 (40.57 - 67.45) | 38.86 ± 13.71 | 34.3 ± 11.17 | **0.004\*** | **<0.001\*** | 0.448 |
| **RVESVi [ml/m<sup>2</sup>]** | 29.26 (21.66 - 39.04) | 21.56 ± 6.27 | 20.23 ± 5.85 | **0.004\*** | **0.003\*** | 0.667 |
| **RVLS septum [%]** | -13.56 ± 7.95 | -19.14 (-24.5 - -12.51) | -21.78 ± 12.81 | 0.068 | **0.024\*** | 0.472 |
| **RVLS FW [%]** | -23.52 ± 9.79 | -28.63 (-33.79 - -20.11) | -27.49 ± 10.93 | 0.213 | 0.182 | 1.000 |

<sup>#</sup>HFrEF vs HFpEF
° HFrEF vs Controls
§ HFpEF vs Controls
ED curvature: end diastolic; norm ED curvature: end diastolic curvature divided by end diastolic 3D volume; ES curvature: end systolic septal curvature; norm ES curvature: end systolic curvature divided by end systolic 3D volume; norm ED-ES curvature mean between end diastolic and end systolic curvatures; Δ rest-peak curvature: difference between mean rest curvature and mean peak curvature; RVEDV: right ventricular end diastolic volume; RVEDVi: right ventricular end diastolic volume index; RVESV: right ventricular end systolic volume; RVESVi: right ventricular end systolic volume index; RVLS septum: right ventricular longitudinal septal strain; RVLS FW: right ventricular longitudinal free wall strain.

The intra-observer variability for IVS curvature measurement was 6% (intraclass correlation coefficient, 0.93), based on a sample of 20 randomly selected subjects. The inter-observer variability was tested in a similar sample and was 9% (intraclass correlation coefficient, 0.92).

A relationship between IVS curvature changes from rest to exercise and peak VO_2_ was observed in HFrEF (r=0,67 p<0.05) but not in HFpEF (*Figure 6*). In HFpEF, along with a correlation between E/e’ and ED curvature (r=0.53, p<0.05) a strong positive correlation was found between the abnormal shape at ES and ED peak curvature and PASP during exercise (respectively r=0.69 and 0.61, p<0.05), and no correlations were found with CO.

**Figure 6.**
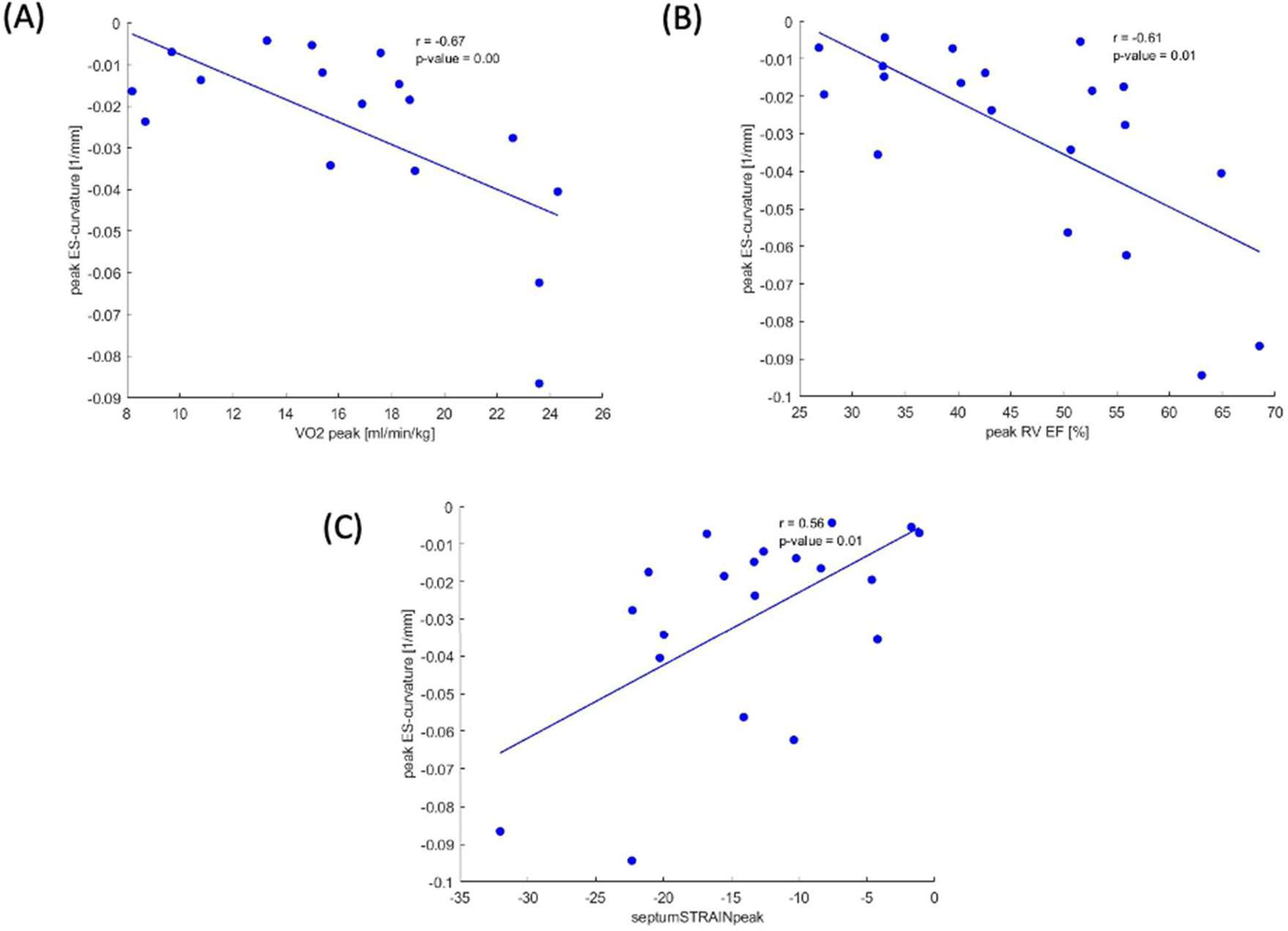
Correlations observed in HFrEF: peak ES-curvature and VO2 peak (A), RV EF (B), RV septum strain (C).

A significant correlation between IVS curvature and delta SV (peak-rest) (r=-0.76; p<0.001) was observed as well as a significant difference in the relationship between IVS curvature and RV to Pc coupling between controls and both HF phenotypes (0.47 ± 0.16 mm/mmHg in HFrEF; 0.40 ± 0.11 mm/mmHg in HFpEF; 1.07 ± 0.39 mm/mmHg in controls; p = 0.162 between HFrEF and HFpEF; p < 0.001 for both HF groups vs. controls) was observed. A trend was noted between impairment of IVS and lower TAPSE/PASP levels (r=0.61, p<0.05 in HFrEF; r=0.61, p<0.05 in HFpEF).

As to the RV strain analysis significant correlations were found in HFrEF between septal curvature with septal and free wall strain (respectively, RVLS septum, r= 0.56, p<0.05, and RVLS FW r= 0.49, p<0.05), ejection fraction (EF) by 3D evaluation (r= −0.61, p<0.05), and fractional area change (FAC) (r= −0.74, p<0.05). In HFpEF, septal curvature correlated with RVLS FW (r= 0.40, p<0.05), EF by 3D evaluation (r= −0.49, p<0.05), and FAC (r= −0.49, p<0.05) (*Figure 7*).

**Figure 7.**
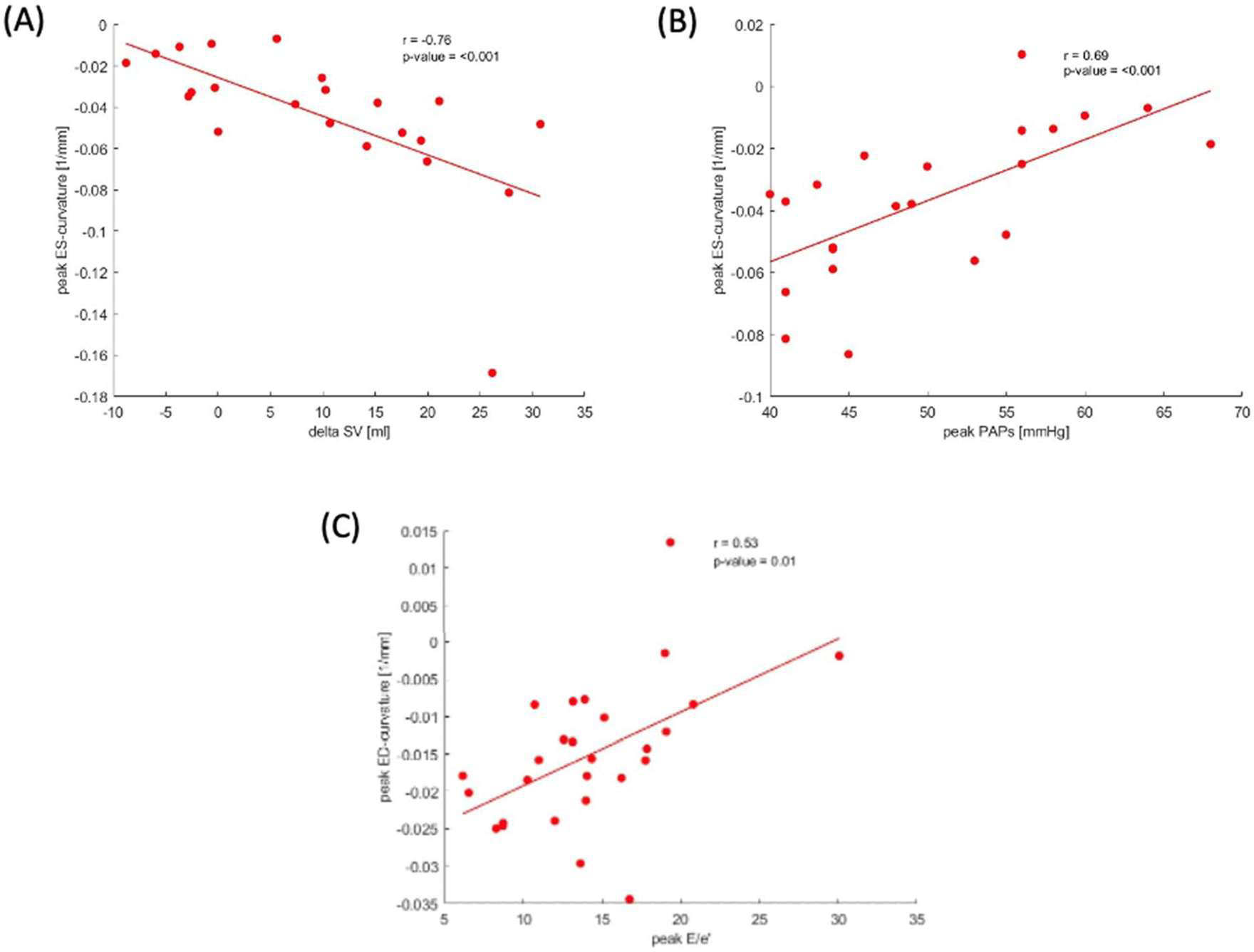
Correlation observed in HFpEF: peak ES-curvature and delta SV (A), PASP (B); peak ED-curvature and peak E/e’ (C).

Multivariate analysis, including ES curvature at peak, ΔSV, and ΔPASP as predictors of VO₂ peak, revealed a significant association between VO₂ peak and end-systolic curvature (model p-value = 0.01) in HFpEF (*Table 4*).

**Table 4.** Multivariate Analysis of VO_2_ peak Predictors.

| Model: VO2peak ~ 1 + ES-curv norm + ΔSV + ΔPAPs |  |  |  |  |
|  | β (SE) | STD ERROR | 95% CI | p-value |
|---|---|---|---|---|
| ES-curv norm | -0.5891 | 18.1432 | -85.33; -8.78 | 0.0189 |
| ΔSV | -0.3623 | 0.0532 | -0.20; 0.03 | 0.1306 |
| ΔPAPs | 0.5073 | 0.0625 | 0.05; 0.31 | 0.0112 |

### Multinomial Logistic and Outcome Analysis

None of the variables included in the multinomial analysis was independently associated with IVS impairment (all p>0.05), suggesting a lack of role in the baseline demographic characteristics or comorbidity burden *(Table 5)*.

**Table 5.**
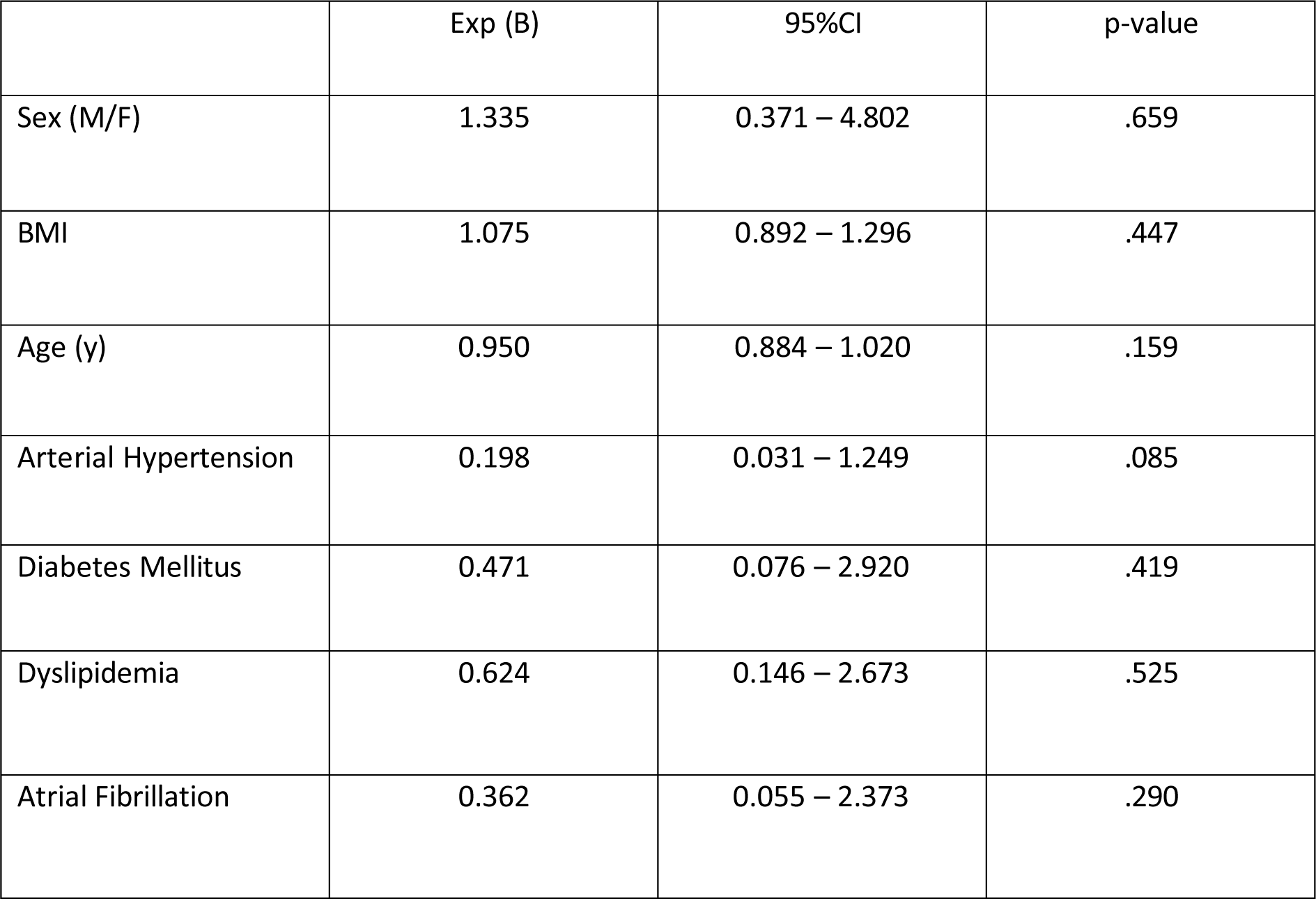
Multinomial Logistic Analysis.

At 12 months of follow-up, 2 cardiovascular deaths and 7 cardiovascular hospitalizations occurred in HF populations, for a total of 9 composite events. Worsening of septal curvature at peak exercise was significantly associated with the composite endpoint of cardiovascular mortality and cardiovascular hospitalization (χ² (1, n=52) = 13.7, p = 0.001). This association was confirmed by Fisher’s exact test (p = 0.001).

## DISCUSSION

The study provides first evidence and new insights into the pathophysiological role of septum distortion across different LVEF-based HF phenotypes during maximal exercise performance (Central Illustration). Findings suggest that the functional and mechanical correlates of impaired RV septum curvature exhibits a different pattern based on LVEF and the specific underlying cardiac remodeling. Especially, the 3-D RV reconstruction technique highlighted a pattern of abnormal curvature (right to left) that for HFrEF is already detectable at rest, whereas for HFpEF becomes evident at peak exercise. In both HFrEF and HFpEF, the left-to-right IVS shift emerged as impactful on exercise performance, cardiac output, and RV-Pc uncoupling.

**Central Illustration.**
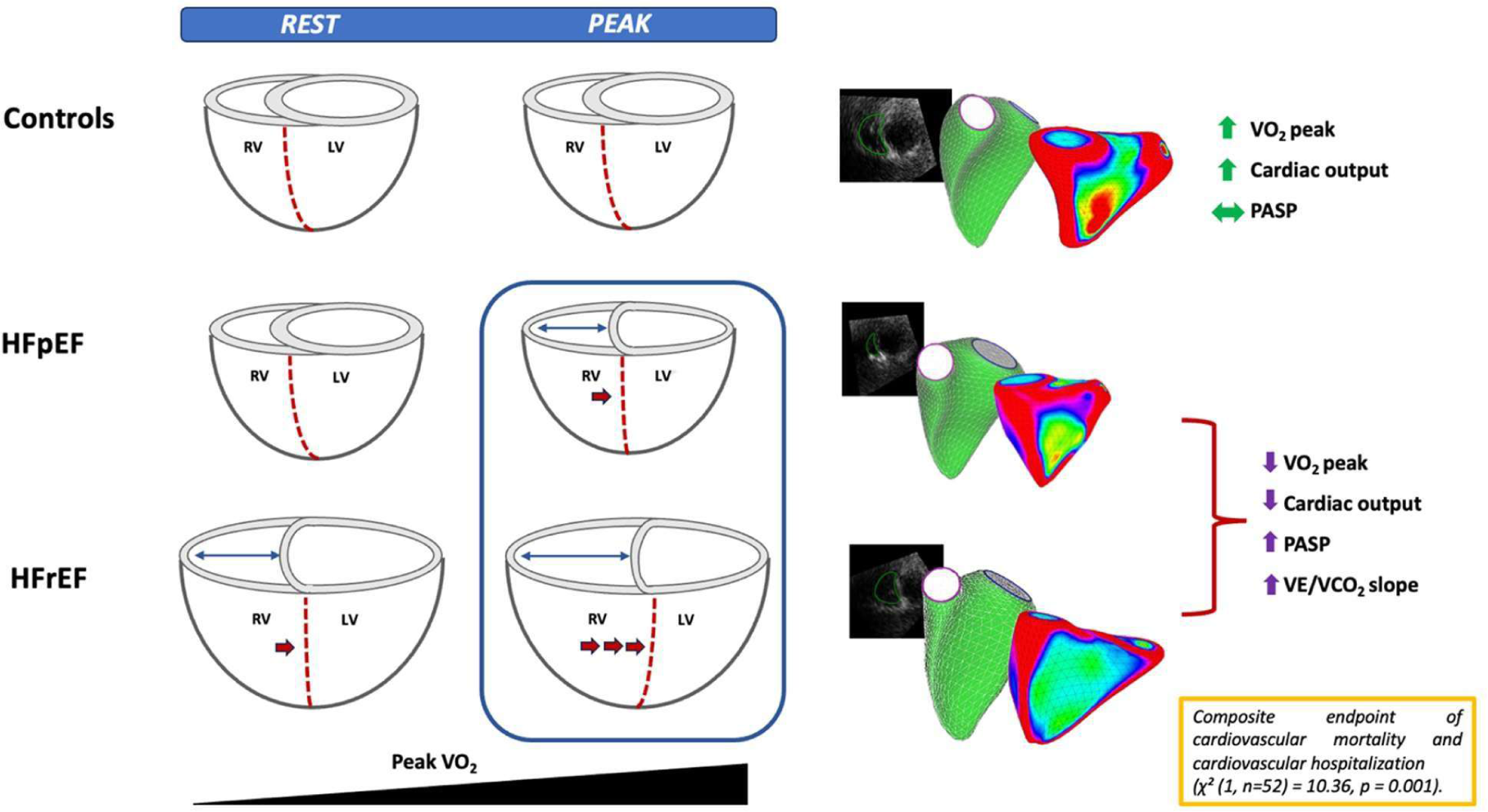
CPET-4D echo morphology and interventricular septum curvature reconstruction at rest and during exercise in controls, HFpEF, and HFrEF. Compared to controls, HFrEF exhibits a larger RV chamber with RV to LV IVS configuration at rest and during peak exercise. HFpEF exhibits a leftward IVS configuration at peak exercise. In both HF groups, gas exchange limitation and a significant increase in PASP were detected.

### Implications of IVS Abnormal Curvature Study During Exercise in HFpEF vs HFrEF

The role of biventricular interdependence and its implications on hemodynamic function of HF patients is well established, with a final result that limits cardiac dynamics and CO output^13,14^. However, the implications of the negative geometrical adaptations have been less studied during maximal exercise and a definitive role in the loss of hemodynamic performance and symptoms’ generation is not yet defined in depth. This has most likely been related to the limited potential of 2D imaging as a reference technique used in the previous reports ^14–16^.

Accordingly, the study of 3D RV dimensional and geometric reconstruction allowed for the gain of more information on cardiac mechanics, enabling a more precise geometrical configuration and functional assessment with some differences and variability in the two HF phenotypes. Indeed, patients with HFrEF showed an abnormal IVS curvature already at rest, which was further emphasized at peak exercise. In contrast, HFpEF patients exhibited a maladaptive geometrical response at peak exercise, suggesting an incoming inability to efficiently handle the progressive increase in preload and especially pulmonary afterload (higher increase in PASP) with a consequent impact on the increase of stroke volume from rest to peak.

The 3D study of the IVS positioning appears to have added value compared to the 2D because previous evidence suggests that overall RV function may remain preserved despite changes in RV free wall; whereas septal dysfunction is associated with a significant decline in overall RV contractile performance^17^.

Overall, our findings suggest that the RV maladaptation to the increasing load during exercise represents a main determinant of symptom surge and limited exercise capacity, even when RV geometry is preserved, and the septum still has a normal position at rest. Thus, the progressive stepwise changes in septal configuration during exercise well represent a target of clinical intervention in these patients.

### RV to Pc uncoupling and IVS Configuration in HF

It is well consolidated that in patients with HF an impaired CO response and consequent abnormal peripheral O2 extraction during exercise is precipitated by RV to Pc uncoupling, given the fundamental role of the right heart as a central determinant of exercise intolerance in HF.

Under increasing loading conditions such as exercise, multiple mechanisms intervene in the RV adaptive response^18^.

Specifically, an increase in chamber stiffness along with progressive pericardial constraint further impairs RV filling and exacerbates chamber dilation.

In this context, our data suggest that IVS deformation represents a mechanical expression of this uncoupling process: Increasing vascular load at rest and exercise induces an afterload mismatch, leading to secondary RV dilatation and, together with pericardial constraint and tricuspid regurgitation, a leftward septal shift.

The progressive increase in load promotes the septum shift toward left and this generates tricuspid leaflet malposition and tricuspid regurgitation. Overall, this sequence of events promotes RV to Pc uncoupling with lung underperfusion, dyspnea sensation, and premature exercise termination. This complex and progressive sequence of events, although not easily detectable in whole, was observed in the present population of HF patients.

Our findings document that the lower curvature values were associated with more significant TR, higher PASPs, and Rv to Pc uncoupling assessed by TAPSE/PASP. Furthermore, a negative correlation between TAPSE/PASP and IVS, along with a negative correlation between IVS and SV supports a mechanistic implication of IVS curvature in the RV to Pc uncoupling.

To support the clinical implications of our results, abnormal IVS dislocation was associated with clinical outcomes, i.e., cardiovascular deaths and hospitalizations for cardiac reasons.

To our knowledge, this is the first study demonstrating how IVS may impact on RV to Pc coupling implying specific attention to the putative role of IVS mechanics in the lung perfusion process during exercise.

### Study limitations

Some limitations should be acknowledged. The evaluation of 3D RV imaging is inherently challenging due to the asymmetrical crescent RV shape and its location in the sub-sternal position, which requires a high level of operator expertise, in addition to the presence of tachycardia and respiratory artifacts.

Patient selection was influenced by the availability of adaptive acoustic windows, potentially introducing a selection bias. As a single-center study, it involved a small sample size of subjects. Nevertheless, this is the first report addressing the role of IVS modification during maximal exercise.

Furthermore, the large number of comparisons performed across groups and parameters increases the risk of type I error; although results were consistent across analyses, a formal correction for multiple testing was not applied, and findings should be interpreted accordingly This hypothesis-generating study points toward further confirmatory findings including larger cohorts and advanced imaging modalities.

### Perspectives and Conclusions

Our data document that attention should be paid to the progressive impairment of IVS curvature as a relevant determinant of exercise performance, RV to Pc uncoupling, and cardiac output limitation in either HFrEF and HFpEF. Underlying mechanisms seem to be similar, but cardiac dimensional differences of HFpEF and HFrEF explain the mode-dependent variation in biventricular adaptations. Moreover, these findings provide a new perspective on potential novel therapeutic targets that may reverse RV geometry and its critical mechanical dependence on the IVS.

## Data Availability

Data are available upon precise and motivated request

## Acknowledgments

Dr Giulia Crisci received an Italian Society of Cardiology (SIC) Research grant, an HFA Research/Training Grant by the Heart Failure Association (HFA) of European Society of Cardiology (ESC) and research grant by the CardioPath program from Federico II University of Naples, Italy.

**No conflict of interest exists**

